# Bridging Gaps in Antenatal Care: Healthcare workers’ Perspectives on the feasibility of an ICT-based reminder and monitoring system in Rural Tanzania

**DOI:** 10.64898/2026.12.24.26371419

**Authors:** Johnson Mshangila, Daniel Joshua, Luciana Mduma, Oscar Mosha, Christopher Mankaba, Charles Marwa

## Abstract

Digital health technologies have the potential to strengthen antenatal care delivery by facilitating communication, promoting appointment adherence and enhancing continuity of care. However, their implementation in rural and resource-constrained settings remains challenging due to infrastructural, technical and operational barriers. This study explored healthcare workers’ perspectives on the feasibility of implementing an Information and Communication Technology (ICT)-based reminder and monitoring system for antenatal care services in rural Tanzania.

An exploratory qualitative study was conducted at Bagamoyo and Mkuranga District Hospitals in Tanzania between April and May 2026. Twelve healthcare workers comprising nurses, medical doctors and data officers, were purposively selected to participate in in-depth interviews. Interviews were audio-recorded, transcribed verbatim and translated into English. Data were analysed thematically using an inductive approach.

Seven themes emerged: technical challenges, infrastructure readiness, perceived benefits, staffing and workload, sustainability, privacy and confidentiality and overall feasibility. Key barriers included unreliable internet connectivity, inadequate ICT personnel, limited mobile phone access, workforce constraints and recurrent operational costs. Participants anticipated that the system could improve workflow efficiency, communication, patient follow-up and information management.

Healthcare workers perceived the ICT-based ANC reminder and monitoring system as feasible, contingent upon addressing technical, infrastructural, human resource and financial constraints. Successful and equitable integration into routine ANC services will require investment in digital infrastructure, workforce capacity, sustainable financing and strategies to address disparities in access to mobile technologies.

## Introduction

Quality antenatal care (ANC) is essential for improving maternal and newborn outcomes, especially in low- and middle-income countries (LMICs) where health systems often struggle to deliver continuous and timely care [1,2]. The World Health Organization (WHO) recommends a minimum of eight ANC contacts throughout pregnancy, commencing within the first 12 weeks of gestation, to improve maternal and perinatal health outcomes, facilitate the early detection and management of pregnancy-related complications, and promote a positive pregnancy experience [3,4]. However, ensuring continuity of ANC services remains challenging in rural settings, where healthcare facilities frequently experience resource constraints, inadequate infrastructure and limitations in human resources [4–6].

Digital health interventions are increasingly being used to strengthen the actual provision of healthcare services [7,8]. Tools such as mobile phone reminders, short message services (SMS) and electronic monitoring platforms enable health facilities to track scheduled visits, identify missed appointments in real time and support timely follow-up [9–11]. These technologies can improve communication between providers and pregnant women, reduce loss to follow-up and help facilities deliver more organised, patient-centred ANC.

Successful integration of digital health tools into routine ANC service provision depends heavily on healthcare workers. Providers are the ones who enter data, send or respond to reminders, interpret system alerts and incorporate digital processes into daily clinical workflows [12]. Their knowledge, skills, attitudes and perceived workload therefore determine whether these tools are used effectively or remain underutilised. In facilities already facing high patient volumes and limited staff, the addition of digital tasks can either support or further strain service delivery [12,13].

Technical and infrastructural readiness also shapes how digital health tools function in ANC provision. Reliable electricity, network connectivity, availability of devices and technical support are necessary for continuous operation. In many rural Tanzanian facilities, intermittent power, poor network coverage and limited ICT support can interrupt system use and reduce the reliability of digital tools for monitoring and following up ANC clients [14]. Ongoing costs related to airtime, maintenance and training further influence the sustainability of these interventions within routine service delivery.

Tanzania has made progress in expanding mobile technology coverage and strengthening national digital health systems, creating opportunities to integrate ICT solutions into maternal health services. However, facility-level differences in infrastructure, staffing and technological capacity mean that the same digital intervention may perform differently across settings [7,8,14]. Understanding healthcare workers’ views on the practical requirements for introducing digital reminder and monitoring systems is therefore critical for designing solutions that fit real-world ANC service provision.

Although digital technologies have increasingly been applied in maternal healthcare, evidence remains limited on healthcare workers’ perspectives regarding the practical requirements for introducing ICT-based reminder and monitoring systems in rural health facilities. In particular, there is a need to understand the technical, infrastructural, workforce and operational conditions that may influence their feasibility and integration into routine ANC services.

This study therefore explored healthcare workers’ perspectives on the technical, infrastructural and operational feasibility of implementing an ICT-based reminder and monitoring system to support ANC service provision at Bagamoyo and Mkuranga District Hospitals in coastal Tanzania.

## Methodology

### Study Design

An exploratory qualitative study was conducted between April and May 2026 using in-depth interviews with healthcare workers to explore the technical, infrastructural, and operational feasibility of implementing an ICT-based reminder and monitoring system for ANC services at Bagamoyo and Mkuranga District Hospitals in Tanzania.

### Study area

The study was conducted in the Reproductive and Child Health (RCH) departments of Bagamoyo and Mkuranga District Hospitals in the Pwani Region of Tanzania. The two hospitals were purposively selected because they serve predominantly rural populations and were among the facilities with relatively highest birth rates in the region.

### Study population and eligibility criteria

The study population comprised healthcare workers involved in the provision and operational support of ANC services at the selected district hospitals. These included nurses, medical doctors and data officers whose roles involved ANC service delivery or the management of ANC patient information. To be eligible, participants had to have worked at their facility for at least six months. This threshold ensured that participants were familiar with the facility-level workflows, organisational practices and operational challenges relevant to the system. Healthcare workers who were unavailable during the data collection period were excluded.

### Sample size

Twelve healthcare workers participated in the study, comprising five nurses, five medical doctors and two data officers. Participants were purposively selected based on their involvement in ANC service provision and their ability to provide relevant information about the ICT-based reminder and monitoring system. Interviews continued until successive interviews were no longer generating substantially new information relevant to the study objectives.

### Sampling and participant recruitment

Purposive sampling was used to select healthcare workers with relevant professional experience and knowledge of ANC service provision and related facility operations. Participants were selected from different professional cadres and with varying levels of work experience to capture diverse perspectives on the feasibility of implementing the ICT-based reminder and monitoring system.

Potential participants were identified based on their professional roles and involvement in ANC services. Eligible healthcare workers were informed about the study objectives, voluntary participation and interview procedures. Informed consent was obtained from those who agreed to participate.

### Areas of inquiry

The study explored healthcare workers’ perspectives, experiences, and views regarding the feasibility of implementing an ICT-based reminder and monitoring system for ANC services. The areas explored included technical requirements, infrastructure readiness, perceived benefits, staffing and workload, operational sustainability, and the privacy and confidentiality of patient information.

### Data collection tool and procedures

Data were collected using a semi-structured interview guide developed to explore healthcare workers’ perspectives on the feasibility of implementing the ICT-based reminder and monitoring system. The guide consisted of open-ended questions in Swahili. Probing questions were used to encourage detailed responses and provide further clarification. Each interview lasted approximately 30 minutes.

The principal investigator (PI) coordinated the study and supervised data collection, including the in-depth interviews. Two research assistants with backgrounds in ICT and clinical practice supported the data collection process, including note-taking. The research team had relevant experience in qualitative research.

Interviews were conducted with selected healthcare workers. With participants’ permission, the interviews were audio-recorded and supplemented with field notes to capture additional observations and relevant information. All audio recordings and field notes were securely stored by the PI. The PI supervised the data collection process to ensure adherence to the study protocol and maintain data quality and ethical standards.

### Trustworthiness of the Study

Several measures were used to support the credibility and consistency of the findings. Interviews were audio-recorded, and field notes were maintained to support accurate documentation of participants’ responses. Participants from different professional cadres were included to capture diverse perspectives. The interview guide was pre-tested at Kisarawe District Hospital, which shares contextual characteristics with the study facilities. Feedback was used to improve the clarity and relevance of the questions. The principal investigator supervised data collection and reviewed the transcripts and emerging codes to support consistency in the analysis.

### Data analysis

Data obtained from the in-depth interviews were transcribed verbatim and translated into English. The transcripts were subsequently imported into NVivo version 12 software for coding and thematic analysis.

An inductive approach was used to analyse the data, allowing themes and sub-themes to emerge from the participants’ responses. The analytical process involved familiarisation with the transcripts, identification of meaningful data segments, generation of initial codes, and grouping related codes into broader categories and themes. The emerging themes were examined to identify patterns and common perspectives regarding the technical, infrastructural, and operational feasibility of implementing the ICT-based reminder and monitoring system.

### Ethical consideration

Ethical approval was obtained from the College of Business Education Research Ethics Review Committee (Ethics Reference No. REC 2026-233-298) and administrative permission from the respective hospitals. The study was conducted in accordance with the principles of the Declaration of Helsinki. All participants were informed about the study objectives, procedures, potential risks, and benefits. They were also assured of their right to decline participation or withdraw from the study at any time without any consequences. Informed consent was obtained from all participants before data collection.

## Findings

### Socio-demographic characteristics for the healthcare workers

Twelve healthcare workers participated in the qualitative study. Participants’ ages ranged from 27 to 56 years, and majority were women (58.3%). The sample comprised five nurses, five medical doctors and two data officers. Professional experience ranged from 2 to 25 years.

**Table 1:** Characteristics of healthcare worker participants.

| **Characteristic** | **Category** | **Frequency (n)** | **Percent (%)** |
|---|---|---|---|
| Sex | Female | 7 | 58.3 |
|  | Male | 5 | 41.7 |
| Age (years) | < 30 | 4 | 33.3 |
|  | 30-39 | 6 | 50.0 |
|  | ≥40 | 2 | 16.7 |
| Professional Cadre | Data officer (DO) | 2 | 16.6 |
|  | Medical Doctor (MD) | 5 | 41.7 |
|  | Nurse (NO) | 5 | 41.7 |
| Working experience (years) | <5 | 5 | 41.7 |
|  | 5–9 | 4 | 33.3 |
|  | ≥10 | 3 | 25.0 |

### Healthcare workers’ perspectives on the feasibility of implementing the ICT-based ANC reminder and monitoring system

Thematic analysis of the in-depth interviews explored healthcare workers’ perspectives on the technical, infrastructural and operational feasibility of implementing the ICT-based reminder and monitoring system for ANC services. The findings are presented under the themes identified during the analysis, with illustrative quotations from participants.

### Technical Challenges

Healthcare workers identified several technical challenges that could hinder implementation of the system. These included unreliable internet connectivity, inadequate ICT personnel, power interruptions and limited user familiarity with digital technologies. Participants particularly emphasised the shortage of technical personnel and the potential delays in resolving system-related problems.

A medical doctor described the limitations of existing technical support:

“Although our hospital has IT technicians, they are few in number. Sometimes a problem that should take one day to solve may take several days.” (MD-03)

Network connectivity was also identified as a potential barrier to integrating the system into routine hospital operations. A nurse explained:

“The major expected challenge is network connectivity in the use and integration of the system within the hospital.” (N-04)

A data officer highlighted the combined effects of connectivity, electricity supply and users’ ability to operate the system:

“One of the expected challenges is internet connectivity. In addition, power outages may sometimes interrupt electricity supply. Another challenge is the understanding of both staff and pregnant women regarding how to use the digital system.” (DO-01)

These accounts suggest that reliable connectivity and electricity, adequate technical support and user training would be important prerequisites for implementation.

### Infrastructure Readiness

Healthcare workers expressed mixed views regarding the availability of infrastructure required to support the system. Although electricity supply was generally considered reliable, gaps in network coverage in some rural areas and limited access to smartphones among pregnant women were identified as important constraints.

A medical doctor described variations in network coverage across the district:

“There are some network challenges in certain areas such as Fukayosi ward. However, electricity is available throughout Bagamoyo District most of the time.” (MD-02)

Concerns were also raised about whether all pregnant women would have access to mobile phones to receive ANC-related information. A nurse noted:

“I am not sure whether all patients are able to use mobile phones to receive information regarding antenatal clinic services.” (N-04)

Similarly, a data officer observed that access to smartphones among pregnant women could be limited, despite healthcare workers’ familiarity with digital technologies:

“Some pregnant women do not own smartphones, although most health workers already have experience using digital infrastructure.” (DO-01)

The findings indicate that differences in network availability and access to mobile devices could limit the reach of the system, particularly among pregnant women in underserved areas.

### Perceived Benefits

Healthcare workers anticipated that the system could improve the organisation and delivery of ANC services. Reported potential benefits included more efficient communication with pregnant women, reduced reliance on paper-based records, easier retrieval of patient information and improved attendance at scheduled appointments.

A medical doctor described the potential contribution of the system to information management and communication:

“It will make work easier because we will have databases for our antenatal clients and improve communication with pregnant women attending RCH services.” (MD-05)

A nurse similarly anticipated improvements in clinic workflow and access to patient information:

“The system will be easy to use because it will help reduce queues among pregnant women since all information will be stored in the system.” (N-03)

The potential contribution to timely ANC attendance was also highlighted by a data officer:

“I think introducing this system will improve antenatal clinic attendance, especially by helping pregnant women attend their appointments on time more easily.” (DO-01)

Overall, healthcare workers perceived the system as an opportunity to strengthen communication, information management and continuity of ANC services.

### Staffing and Workload Challenges

Staff shortages and existing workloads were identified as potential barriers to implementation. Health workers expressed concern that introducing an additional digital system could place further demands on already limited human resources. Some considered additional staffing necessary to support its effective operation.

A medical doctor explained:

“Health workers are few while clients are many, similar can be said to the ICT workers so increasing staff would help the system function effectively.” (MD-05)

A nurse also emphasised the need for adequate staffing:

“For the system to function effectively, the number of staff should increase slightly in order to reduce workload among hospital workers.” (N-03)

However, health workers also recognised that the system could reduce some aspects of workload through improved data management and operational efficiency. A data officer stated:

“It will help health workers reduce workload and also improve the availability of accurate real-time data.” (DO-01)

These findings highlight a potential tension between the additional demands associated with introducing a new system and its anticipated longer-term contribution to workload reduction. Adequate staffing and appropriate integration into existing workflows may therefore be important for successful implementation.

### Sustainability of the ICT-Based System

Health workers raised concerns about the resources required to maintain the system over time. These included internet costs, ICT equipment, technical maintenance and the need to adapt to new technologies. Uncertainty about staff responsibilities when introducing new systems was also identified as a potential challenge.

A medical doctor described possible staff concerns about the introduction of new responsibilities:

“Staff sometimes become hesitant whenever a new system is introduced because they worry about responsibilities and who will become the focal person for that particular system.” (MD-02)

A nurse identified the financial implications of maintaining the system:

“One challenge I foresee is the operational cost of the system because it will require internet bundles and more ICT equipment for it to function effectively.” (N-04)

The need for continued investment in infrastructure and operational resources was also emphasised by a data officer:

“One challenge may be the operational costs of the system and the infrastructure required for the system to function effectively.” (DO-02)

These accounts suggest that the sustainability of the system would depend not only on its initial implementation but also on the availability of recurrent financial and technical resources.

### Privacy and Confidentiality of Patient Information

Health workers generally perceived the digital system as having the potential to improve the confidentiality and security of patient information compared with paper-based records. Password-protected access was identified as one potential advantage of digital information management.

A medical doctor compared the perceived security of digital and paper-based records:

“With paper records, anyone can access the information, but with a digital system there are passwords, making it harder for information to leak outside the hospital.” (MD-01)

A nurse also anticipated improvements in the protection of patient information:

“This system will help protect the privacy of patients’ information better than the current paper-based procedures.” (N-05)

The importance of maintaining confidentiality when handling information about pregnant women was further emphasised by a data officer:

“This system can improve the security and privacy of pregnant women’s information because confidentiality is very important when handling clients’ information.” (DO-01)

Health workers therefore viewed digital record management as a potential means of strengthening patient confidentiality. However, these findings reflect healthcare workers’ expectations and do not establish the actual security performance of the system.

### Overall Feasibility of the ICT-Based ANC Reminder and Monitoring System

Despite the challenges identified, participants generally considered the ICT-based ANC reminder and monitoring system feasible within the hospital setting. Their assessments were conditional on addressing infrastructure limitations, shortages of ICT personnel, staff training, operational costs and pregnant women’s access to mobile phones.

A medical doctor identified the shortage of ICT specialists as a particularly important concern:

“The biggest challenge is the shortage of ICT specialists, while most other problems can be solved more easily by the hospital.” (MD-03)

Similarly, a nurse highlighted the potential implications of inadequate network connectivity and limited technical personnel:

“Problems that may cause the system to fail include network issues and the shortage of ICT personnel in the hospital.” (N-04)

In contrast, a data officer emphasised healthcare workers’ existing experience with digital devices as a factor that could facilitate implementation:

“Implementation of this system is feasible because many healthcare providers already have experience using tablets and computers.” (DO-02)

Nevertheless, the same participant noted that limited mobile phone ownership could prevent some pregnant women from receiving appointment reminders and other health information:

“Some pregnant women may fail to receive appointment reminders and other health information from the hospital because they do not own phones.” (DO-02)

Taken together, the findings suggest that healthcare workers viewed implementation of the system favourably, while recognising that its feasibility would depend on addressing technical, infrastructural, human resource and financial constraints. In particular, reliable connectivity, adequate technical support, appropriate staff preparation and equitable access to mobile devices were considered important conditions for implementation.

## DISCUSSION

This study explored healthcare workers’ perspectives on the feasibility of implementing an ICT-based reminder and monitoring system for ANC services in rural Tanzania. Seven themes emerged: technical challenges, infrastructure readiness, perceived benefits, staffing and workload, sustainability, privacy and confidentiality, and overall feasibility.

### Technical barriers

This study identified unreliable internet connectivity and shortage of ICT personnel at the hospital facilities as the most prominent technical barriers to implementation of the ICT-based reminder and monitoring system. Healthcare workers consistently expressed concern that network instability could disrupt real-time data transmission and the timely delivery of appointment reminders to pregnant women, while insufficient ICT staffing could delay troubleshooting and system maintenance.

Studies from Tanzania and other low- and middle-income countries have reported similar findings, where unreliable internet connectivity and inadequate technical support have been frequently cited as barriers to successful digital health implementation in public health facilities, particularly in rural and peri-urban settings [14,15]. Systematic reviews have similarly highlighted ICT personnel shortages as a critical bottleneck in sustaining digital health systems which reflect a systemic and widespread challenge facing digital health initiatives in low- and middle-income health settings [16].

These findings suggest that the successful implementation of the ICT-based reminder and monitoring system would require investment in reliable internet connectivity, backup infrastructure, adequate ICT personnel and clear procedures for troubleshooting and system maintenance.

### Infrastructure readiness

This study found that while electricity supply was considered relatively reliable within the district, poor network coverage in rural areas and limited smartphone ownership among pregnant women were identified as infrastructural barriers to effective implementation of ICT-based reminder and monitoring system.

Studies from Tanzania have reported that rural populations of pregnant women continue to face significant gaps in mobile network coverage and device ownership, limiting the reach of digital health interventions [14,15]. Similarly, studies from Kenya and Malawi have found that limited phone ownership among pregnant women was a major equity concern in mHealth program implementation, with the most vulnerable and hard-to-reach women being least likely to own or have consistent access to a mobile device [17,18]. Collectively, these findings are consistent with the current study and highlight that infrastructure gaps disproportionately affect rural and low-income women.

These findings suggest that the use of basic mobile phone technologies features, such as SMS, rather than relying exclusively on smartphone applications could extend the system’s reach to pregnant women without smartphones. However, improving network connectivity in underserved rural areas would remain essential.

### Perceived benefits

Healthcare providers in this study perceived that the ICT-based reminder and monitoring system would improve workflow efficiency, reduce paper-based documentation, enhance communication with pregnant women and ultimately improve timely ANC attendance.

This finding aligns with evidence from across Africa, where healthcare providers have consistently reported perceived efficiency gains as a key motivator for supporting digital health system adoption. A study conducted in Tanzania found that healthcare workers who perceived digital health tools as capable of reducing their administrative burden were significantly more likely to support their implementation and use them consistently [7,8].

Studies from other sub-Sahara Africa Countries reported similarly that providers viewed digital health systems as valuable tools for improving patient follow-up and reducing missed appointments at clinics [17,18]. The consistency with these studies suggesting that the anticipated operational benefits of ICT-based reminder and monitoring system are widely recognized among healthcare providers across different African settings.

These findings highlight the importance of involving healthcare providers in system design, orientation and implementation planning. Their engagement may encourage acceptance, ownership and sustained use of the system.

### Staffing and workload

Healthcare providers expressed concern that existing staff shortages and high workload could undermine effective implementation of the ICT-based reminder and monitoring system, with most participants emphasizing the need for additional staff to manage system-related responsibilities alongside routine clinical duties. However, a divergent perspective emerged, with some providers viewing the system as a long-term mechanism for reducing workload through improved efficiency and data management. This tension between short-term implementation burden and long-term efficiency gains is well documented in the mHealth literature across Africa.

A study from Tanzania reported that healthcare workers in understaffed facilities were more likely to resist new digital systems during the initial implementation phase, perceiving them as adding to an already unsustainable workload [7,19]. Similar findings from Uganda noted that without adequate staffing support during the transition period, digital health systems risked being abandoned or underutilized despite their potential benefits [20].

These findings suggest that the implementation should be supported by a realistic assessment of staffing needs, adequate training and integration of digital tasks into existing workflows. Additional support during the initial implementation period may help minimise workload pressures on healthcare workers.

### Sustainability of the ICT-based system

This study identified operational costs, recurrent internet expenses, equipment maintenance needs, and staff resistance to new systems as the primary threats to long-term sustainability of the ICT-based reminder and monitoring system. These findings are consistent with a systematic review of mHealth interventions in Africa found that the majority of digital health programs that demonstrated effectiveness at the pilot stage failed to achieve long-term sustainability primarily due to inadequate funding for recurrent operational costs and insufficient institutional ownership [21,22].

In Tanzania specifically, the donor-dependent health technology initiatives frequently collapse following the withdrawal of external funding, underscoring the importance of integrating digital health systems into government health budgets and national health information system frameworks [9].

These findings suggest that the sustainability planning must begin at the design stage, including integrating the ICT-based reminder and monitoring system, within existing national health information infrastructure, securing government commitment for recurrent funding, conducting thorough staff orientation to ensure institutional ownership and long-term utilization benefits to the pregnant women.

### Privacy and Confidentiality

Healthcare providers consistently perceived the ICT-based system as superior to paper-based records in protecting pregnant women’s confidentiality and privacy, highlighting the password protection and restricted access the key advantages of the digital systems.

Study conducted in Tanzania expressed consistent finding on the greater confidence in the security of well-designed digital health systems compared to paper-based records [23]. Similarly, studies from Kenya and South Africa have revealed that both providers and patients perceived electronic health records as more secure than paper-based systems, particularly for sensitive health information on their health status [10,24]. The consistency in these findings reflects a broadly positive perception of digital systems as confidentiality-enhancing tools among African healthcare providers.

These findings suggest that the privacy and security features should be communicated early during system introduction to both healthcare providers and pregnant women, as privacy and confidence in data security may serve as an important facilitator of system acceptance and sustained use among both providers and clients.

### Overall Feasibility

Healthcare providers expressed optimism on the feasibility of implementing the ICT-based ANC reminder and monitoring system across health facilities in coastal region of Tanzania, viewing it as achievable but contingent upon resolving key challenges related to operational costs, staff training, internet connectivity, ICT staffing and phone accessibility among pregnant women.

Studies from Tanzania have described the feasibility of digital health intervention at public health facilities as feasible and beneficial, but consistently highlighted resource constraints, infrastructure deficiencies and workforce readiness as preconditions that must be addressed prior to successful implementation of the digital health intervention at the public health facilities [7,14,15]. This pattern is further similarly with broader evidence from kenya, Rwanda and South Africa studies which reported that while digital reminder systems demonstrated strong potential for improving ANC utilization, successful implementation consistently required addressing contextual infrastructure, human resource, and equity barriers prior to scale-up [10,25,26].

These findings suggest that the introduction ICT-based reminder and monitoring system will require strong stakeholder engagement, infrastructure investment, ongoing monitoring and evaluation to maximize the likelihood of acceptability and long-term sustainability of the system.

### Study limitation and mitigation

The study relied on self-reported information from healthcare workers, which may have been subject to recall and social desirability biases. The pre-tested interview guide and probing questions encouraged detailed responses and allowed participants to seek clarification when needed. Additionally, the recruitment of participants from only two hospitals may limit the transferability of the findings to other healthcare settings.

## Conclusion

Healthcare workers viewed the ICT-based reminder and monitoring system favourably, recognising its potential to improve workflow efficiency, patient communication and ANC follow-up. However, unreliable internet connectivity, inadequate infrastructure, shortages of ICT personnel, workforce constraints and operational costs were identified as key implementation challenges. The system has the potential to support timely ANC attendance, communication, continuity of care and improved maternal and neonatal health outcomes, provided these barriers are addressed.

The Ministry of Health and health development partners should support its integration into routine ANC services through adequate financial and technical resources. Health facility managers should address staffing gaps and improve patient flow, while mobile ANC services should be considered to reduce geographical and financial barriers to care. Community health education and broader health system strengthening are also essential to support equitable implementation and long-term sustainability.

## Data availability

Participant data were anonymized using professional cadre and study codes. These identifiers may still be traceable in the local context, so full de-identification is not possible and public sharing of this dataset would breach the conditions approved by the College of Business Education Research Ethics Review Committee. Data may be made available upon reasonable request and after approval from the College of Business Education Research Ethics Review Committee.

## Acknowledgements

The authors thank the healthcare workers involved in this study. We also acknowledge the research assistants who supported data collection.

